# Exploring semantic alignment and contextual faithfulness of small language model responses in retrieval-augmented generation for patient-informed hearing-health questions in Brazilian Portuguese

**DOI:** 10.64898/2026.12.02.26369313

**Authors:** Hector Gabriel Corrale de Matos, Larissa De Conti Pereira, Kátia de Freitas Alvarenga, Kelton Augusto Pontara da Costa, Lilian Cássia Bórnia Jacob

**Affiliations:** Bauru School of Dentistry, University of São Paulo, Bauru, Brazil; Department of Computer Science, São Paulo State University, Bauru, Brazil

**Keywords:** Generative Artificial Intelligence, Natural Language Processing, Information Storage and Retrieval, Audiology, Hearing Loss, Patient Education as Topic

## Abstract

Small language models (SLMs) may offer a computationally accessible approach to providing hearing-health information, but the contribution of retrieval-augmented generation (RAG) to response quality remains unclear. This exploratory paired study compared semantic alignment and contextual faithfulness of SLM responses to patient-informed hearing-health questions in Brazilian Portuguese. An audiologist formulated 60 questions from six terms identified in interviews with patients with hearing loss. Qwen2.5-7B-Instruct generated responses without retrieval (No-RAG), with Wikipedia (RAG-WP), with Wikidata (RAG-WD), and with both sources (RAG-Combined). Evaluation covered question–answer semantic alignment, faithfulness to retrieved context (RAG conditions only), retrieval performance, and human ratings of health information validity and contextual grounding under masked conditions. Paired Bayesian comparisons showed no clear retrieval advantage for Wikipedia or Wikidata. Semantic alignment favoured RAG-WD and RAG-Combined over No-RAG, and RAG-Combined over RAG-WP, with no clear advantage of RAG-Combined over RAG-WD. Contextual faithfulness favoured RAG-WP and RAG-Combined over RAG-WD, with no demonstrated difference between RAG-WP and RAG-Combined. Human ratings of health information validity and contextual grounding were descriptively higher in the RAG conditions than in No-RAG. Associations between automated metrics and human ratings were not statistically significant after correction. Findings suggest that the contribution of RAG to SLM-generated responses in Brazilian Portuguese depends on the knowledge source and the outcome assessed. No single configuration demonstrated superiority across all outcomes. Evaluation of hearing-health responses may integrate retrieval measures, semantic alignment, contextual faithfulness, and human assessment.

## 1 Introduction

Patients with hearing loss often face communication barriers in healthcare settings (Hazelwood et al., 2026; Parmar et al., 2025; Terry et al., 2025). Beyond clinical encounters, accessing online health information may present additional barriers for deaf individuals (Chandanabhumma et al., 2024). Digital health literacy includes the skills required to find, understand, and use electronic health information (Norman & Skinner, 2006). Generative artificial intelligence may increase or reduce socioeconomic inequalities (Capraro et al., 2024). Language models raise concerns in healthcare about the reliability and safety of generated information (Esmaeilzadeh, 2025; Harrer, 2023; Moulaei et al., 2024; Sallam, 2023). For example, a study of ChatGPT in medical education illustrated the risk of fabricated research references (Eysenbach, 2023). Healthcare applications of language models may benefit from systematic evaluation (Dwivedi et al., 2023; Reddy, 2024). Evaluation frameworks distinguish aspects of response quality and patient safety (Gwóźdź-Broczkowska, 2026; Tam et al., 2024). In hearing health, variability in readability metrics has been investigated (Matos et al., 2026b). Evidence on retrieval-augmented generation (RAG) using small language models (SLMs) for patient-informed hearing-health questions remains limited.

SLMs may offer a computationally accessible alternative to larger language models in healthcare (Garg et al., 2026). Model optimisation techniques include distillation, pruning, and quantisation (Hasan et al., 2025). A systematic review of clinical SLMs, restricted to models with up to four billion parameters, found limited and heterogeneous evidence on performance, safety, and deployment feasibility (Gorenshtein et al., 2026). Previous reviews of clinical language-model evaluation also reported heterogeneity in evaluation methods (Bedi et al., 2025; Shool et al., 2025). Retrieval-augmented and knowledge-grounded methods may improve medical question answering (Xiong et al., 2024).

Collaboratively maintained resources such as Wikipedia and Wikidata provide different types of information for information retrieval and natural language processing (NLP). Wikipedia provides textual and semi-structured content, whereas Wikidata represents entities and relationships in structured form (Mehdi et al., 2017; Vrandečić & Krötzsch, 2014). Medical language-model evaluation may benefit from assessment of clinical knowledge and safety (Singhal et al., 2023). In hearing health, educational initiatives in Brazilian Portuguese have improved hearing-health information on Wikimedia projects (Morata et al., 2024). Cross-lingual transfer and multilingual evaluation have been investigated in NLP (Goyal et al., 2022; Pfeiffer et al., 2020). Evaluation of SLM responses in Brazilian Portuguese could extend research beyond English-language settings.

Evidence on SLM performance in answering hearing-health questions remains limited. This exploratory paired study compared semantic alignment and contextual faithfulness of SLM responses to patient-informed hearing-health questions in Brazilian Portuguese. Evaluation covered four generation conditions: No-RAG, RAG-WP (Wikipedia), RAG-WD (Wikidata), and RAG-Combined (both sources). Comparisons assessed question–answer semantic alignment across all four generation conditions and contextual faithfulness across RAG conditions with non-empty retrieved context. Separately, retrieval analysis compared source performance to help interpret differences in generated responses. Human evaluation supplemented the automated measures.

## 2 Methods

This study used a paired experimental design with patient interview transcripts for lexical analysis, question construction, and comparison of SLM responses across generation conditions. Reporting followed elements from TRIPOD-LLM (Gallifant et al., 2025) and MI-CLAIM-GEN (Miao et al., 2025).

### 2.1 Ethics

The Research Ethics Committee of the Bauru School of Dentistry, University of São Paulo, approved the study under process no. 6.823.110. All participants provided written informed consent in accordance with Resolution 466/2012 of the Brazilian National Health Council.

### 2.2 Study Design

This study followed five stages: (1) the interview corpus was transcribed, anonymised, normalised, and analysed for lexical characteristics; (2) hearing-health terms were identified and used to construct the clinical question set; (3) two knowledge bases were constructed from Wikipedia (WP) and Wikidata (WD), both sources were indexed, and four generation conditions were evaluated: No-RAG (baseline), RAG-WP, RAG-WD, and RAG-Combined; (4) responses were generated using different random seeds, automated and retrieval metrics were computed, and human evaluation by specialists was conducted; and (5) paired Bayesian inference was applied, with sensitivity analyses for context truncation and cross-encoder thresholds, assessment of inter-rater agreement, automatic–human metric associations, and simulation-based power analysis.

### 2.3 Participants and Setting

Recruitment included adults (≥ 18 years) by convenience sampling after diagnostic or follow-up audiological visits at the Speech-Language Pathology and Audiology Clinic of the University of São Paulo, Bauru, São Paulo, Brazil, between August 2025 and February 2026. Eligibility criteria included hearing loss confirmed by pure-tone audiometry according to World Health Organisation criteria (World Health Organization, 2021) and the ability to respond independently to a semi-structured interview. A previous study developed the questionnaire to assess digital health literacy in hearing health and described both the questionnaire and the interview corpus used in this study (Matos et al., 2026a). Eligibility criteria excluded participants with documented severe cognitive decline that could limit independent interview participation. Of the 22 individuals assessed, two did not provide written informed consent, leaving 20 enrolled participants. Participants were invited after their appointments to take part in interviews lasting 10 to 15 minutes. Interviews followed a structured questionnaire (Appendix A), and the sessions were audio-recorded, transcribed, and subjected to lexical analysis (Matos et al., 2026a). Lexical analysis excluded five interviews containing fewer than 100 tokens, resulting in a final corpus of 15 interviews. This report presents the demographic and clinical characteristics of all 20 enrolled participants because the lexical analysis used the aggregated interview corpus and did not link individual clinical data to transcripts in the final subset.

The sample comprised 11 men (55.0%) and 9 women (45.0%), with a mean age of 64.8 years (SD 11.3, range 28–79). Most participants had bilateral and symmetric sensorineural hearing loss. Mild hearing loss was the most frequent severity. Four participants (20.0%) reported hearing-aid use, and 15 (75.0%) reported tinnitus. Participants had few potentially confounding comorbidities.

### 2.4 Transcription and Corpus Construction

The Vosk speech recognition toolkit and the Brazilian Portuguese model vosk-model-pt-fb-v0.1.1-20220516_2113 were used to transcribe the audio-recorded interviews. Transcription converted the original .m4a recordings into text files. Subsequently, manual review removed identifying information and corrected transcription irregularities and speech variations. Processing and review of audio recordings and transcripts occurred locally without shared networks or cloud infrastructure.

Text normalisation removed accents and applied case folding. Next, preprocessing merged multi-word terms such as *perda auditiva* (hearing loss) into single tokens and removed Portuguese stopwords before subsequent analysis. Lexical analysis identified hearing-health terms in patient narratives by matching transcripts against a predefined dictionary compiled by an audiologist. Term frequency and document-frequency measures then quantified term occurrence and distribution. Metrics for each transcript included raw token count, content-token count, type-token ratio, lexical density, and sentence count. Variation in document length and interview duration across participants motivated the use of type-token ratio as a descriptive measure.

### 2.5 Vocabulary Growth Analysis

Vocabulary growth analysis quantified cumulative lexical innovation across the ordered interview corpus. For each document, lexical analysis calculated the innovation rate as newly observed types divided by cumulative vocabulary size in preceding documents. Document 1 produced an innovation rate of 100%, and early documents could produce rates above 100% when newly observed types exceeded the previously accumulated vocabulary. Previous linguistic research has examined vocabulary accumulation across the lifespan (Baayen et al., 2021). To account for interview-order effects in vocabulary growth, lexical analysis calculated the mean cumulative vocabulary size and standard deviation at each position across 200 random permutations of the interview sequence. A 7% innovation rate was used as a reference for reduced cumulative vocabulary growth. Figure 1 shows the resulting vocabulary-growth pattern and permutation-based variability. This procedure assessed vocabulary growth rather than thematic or qualitative saturation.

**Fig. 1.**
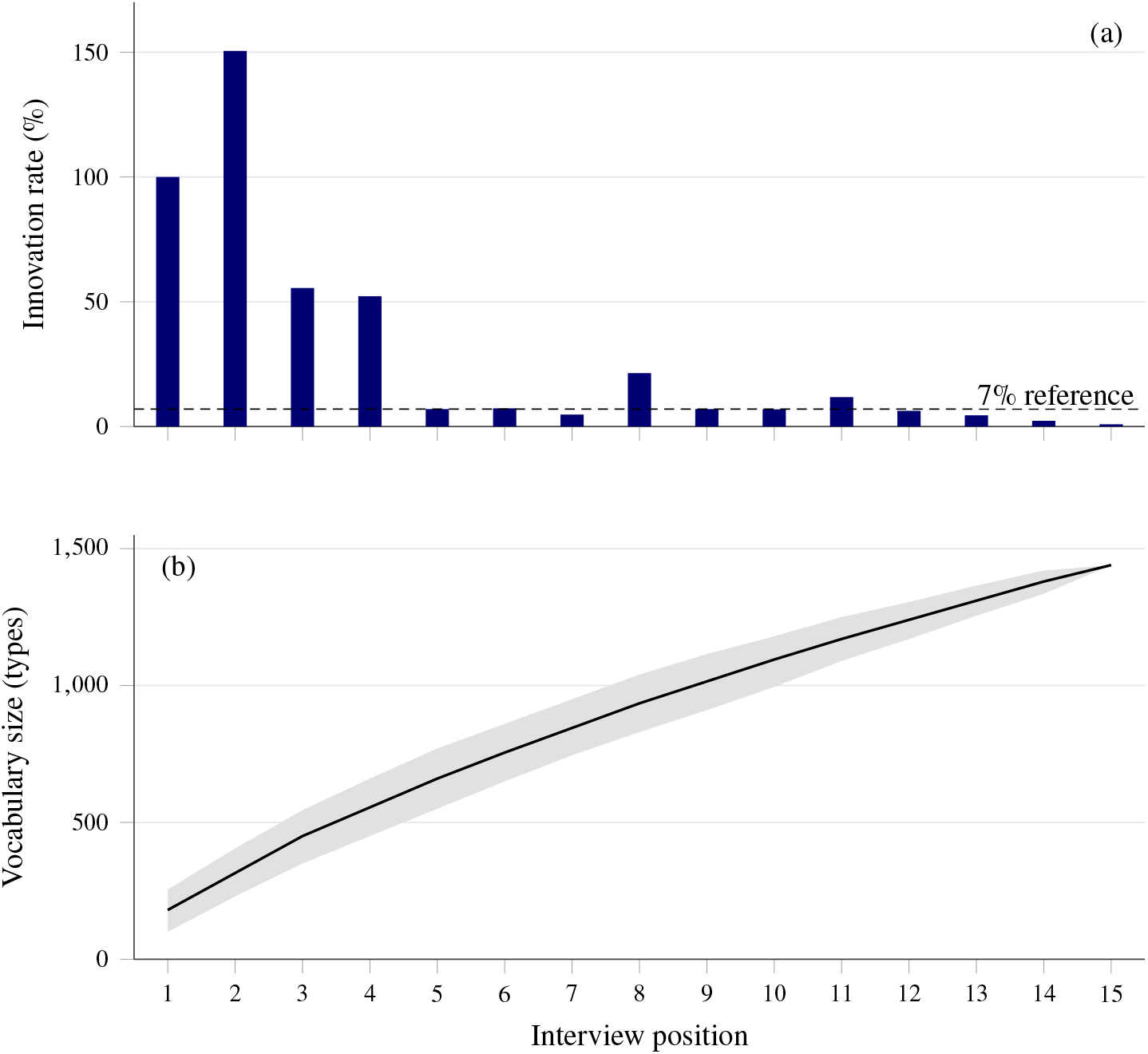
Lexical innovation and cumulative vocabulary growth across 15 interviews. (a) Innovation rates for the ordered corpus, with a dashed reference line at 7%. (b) Mean cumulative vocabulary size (solid line) and ±1 standard deviation (shaded band) from 200 random permutations of the interview sequence. The reference threshold does not establish thematic saturation.

### 2.6 Term Selection and Question Generation

Lexical analysis applied unigram tokenisation after preserving the predefined multi-word domain terms. Term frequency (TF) represented raw occurrence counts, and document frequency (DF) represented the number of transcripts containing a term. Lexical analysis computed inverse document frequency (IDF) as

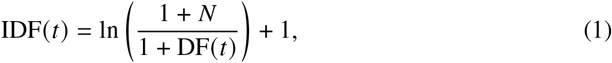

where *N* denotes the number of transcripts. Per-document TF-IDF was calculated as TF × IDF. Mean TF–IDF was calculated across documents containing the term as TF(*t*) IDF(*t*)/DF(*t*), where TF(*t*) denotes the total term frequency across the corpus. Lexical analysis computed Positive Pointwise Mutual Information (PPMI) within a four-token sliding window as

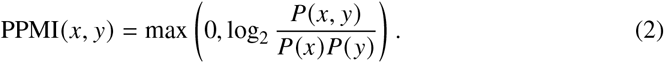

Lexical analysis retained the maximum PPMI associated with each target term. Lexical analysis identified six Portuguese terms: *zumbido*, *perda auditiva*, *aparelho auditivo*, *colesteatoma*, *otosclerose*, and *tontura*. Table 1 summarises the TF, DF, IDF, average TF–IDF, and PPMI values for these terms.

**Table 1.** Lexical statistics for the six audiology terms selected from the interview corpus, calculated across the final corpus of *N* = 15 interview transcripts. TF, term frequency; DF, document frequency; IDF, inverse document frequency; TF–IDF (Avg), average per-document TF–IDF score across documents containing the term; PPMI, positive pointwise mutual information within a four-token window.

| Term (Portuguese) | Gloss (English) | TF | DF | IDF | TF–IDF (Avg) | PPMI |
|---|---|---|---|---|---|---|
| *zumbido* | tinnitus | 96 | 11 | 1.29 | 11.24 | 6.59 |
| *perda auditiva* | hearing loss | 55 | 10 | 1.37 | 7.56 | 3.11 |
| *aparelho auditivo* | hearing aid | 43 | 8 | 1.58 | 8.47 | 4.85 |
| *colesteatoma* | cholesteatoma | 2 | 1 | 3.08 | 6.16 | 7.17 |
| *otosclerose* | otosclerosis | 1 | 1 | 3.08 | 3.08 | 0.00 |
| *tontura* | dizziness | 1 | 1 | 3.08 | 3.08 | 0.00 |

An audiologist used the six terms to formulate 60 natural-language, patient-informed questions, with 10 questions per term (Appendix B). Questions covered definitions, aetiologies, diagnosis, treatment, symptoms, risk, and related clinical topics. Question development drew on topics identified in the interview corpus rather than on spontaneous patient responses.

### 2.7 Knowledge Base Construction

Corpus construction produced two knowledge bases as separate JSON collections representing Wikipedia (WP) and Wikidata (WD). Wikipedia content comprised 180 Portuguese-language articles from the Audiology category (https://w.wiki/9SKp), whereas the Wikidata corpus comprised 420 items from the WikiProject Hearing Health focus list (https://w.wiki/TMSU). Extraction in June 2026 retrieved all available audiology-related entries for both corpora. For Wikipedia, extraction read the JSON content field and used summary when content was unavailable. For Wikidata, the pipeline first retrieved entities as structured data using their QIDs. These data included labels, descriptions, aliases, sitelinks, and property-value claims. Claim enrichment replaced property identifiers such as P31 (instance of) or P279 (subclass of) with their corresponding names. Verbalisation converted these data into paragraphs and combined the information for each entity into a description stored as JSON.

Before indexing, the same cleaning routine processed both sources. Text cleaning removed patterns corresponding to PIDs, QIDs, and HTTP(S) URLs and normalised whitespace. Thereafter, tokenisation with Qwen/Qwen2.5-7B-Instruct segmented documents into chunks of at most 512 tokens. Chunking accumulated paragraphs below the chunk limit in the current chunk and split longer paragraphs at sentence boundaries until each chunk reached the 512-token limit. This procedure discarded chunks with fewer than 30 tokenizer tokens and applied no fixed overlap between adjacent chunks.

Embedding generation used paraphrase-multilingual-MiniLM-L12-v2 to encode each chunk (Reimers & Gurevych, 2020; Sentence Transformers, 2021). Subsequently, index construction L2-normalised embeddings (scaled to unit Euclidean norm) and indexed them with FAISS IndexFlatIP (Facebook AI Similarity Search with exact inner-product ranking) (Douze et al., 2026). Because the index used normalised embeddings, inner-product ranking was equivalent to cosine-similarity ranking.

### 2.8 Retrieval Pipeline

For each question and knowledge source, the dense retriever returned up to 32 candidates. This value corresponded to four times *K* (the target number of retrieved candidates), set to 8. When a knowledge base contained fewer than 32 chunks, the dense retriever considered all available chunks. Next, lexical scoring used BM25 (Best Matching 25, a term-based ranking function) with whitespace tokenisation over these dense-retrieval candidates (Robertson & Zaragoza, 2009). Dense and BM25 scores were independently min–max normalised and combined as

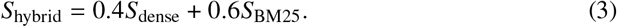

Hybrid ranking sorted candidates by score and retained the eight highest-scoring candidates for cross-encoder reranking. Both sources followed this procedure.

Retrieval reranking used the cross-encoder cross-encoder/mmarco-mMiniLMv2-L12-H384-v1. The model jointly encoded question–chunk pairs and assigned a relevance score to each pair (Sentence Transformers, 2022). Reranking then sorted candidates by this score. In RAG-Combined, the pipeline concatenated the independently retrieved WP and WD candidate sets and jointly reranked them with the same cross-encoder. Four evaluation conditions were No-RAG, RAG-WP, RAG-WD, and RAG-Combined. No-RAG generated an answer from the question alone; RAG-WP retrieved and reranked evidence from Wikipedia; RAG-WD retrieved and reranked evidence from Wikidata; and RAG-Combined pooled candidates from both sources and applied joint cross-encoder reranking before context construction.

For answer generation, the system included a candidate in the context when its cross-encoder score exceeded zero. Each context entry combined the title and chunk text. Tokenisation truncated the context to 2,048 tokens before context injection and used no separate fixed packing budget.

### 2.9 Response Generation

Response generation used Qwen/Qwen2.5-7B-Instruct, a 7-billion-parameter decoder-only transformer classified in this study as a small language model (SLM) (Yang et al., 2025). Model loading applied 4-bit NF4 quantisation and double quantisation through bitsandbytes, using half-precision computation (Dettmers et al., 2023). Tokenisation applied the model’s chat template, and the system instruction required direct responses in Brazilian Portuguese. No-RAG and RAG conditions used the same system instruction. For RAG conditions, the pipeline tokenised the retrieved context separately and passed it through the language model with caching enabled. Model inference returned a key-value cache. Subsequently, generation used the cache together with context and prompt token IDs. Accordingly, this implementation used KV-cache (key-value cache) injection rather than prompt concatenation alone.

The context tokenizer accepted up to 2,048 tokens, whereas the question-and-system-prompt tokenizer accepted up to 2,176 tokens. Response generation produced a maximum of 512 new tokens and used greedy decoding or nucleus sampling according to the selected temperature. Decoding used the tokenizer EOS (end-of-sequence) token with the Qwen chat template.

The system prompt was:

*“Respond objectively and directly. It is mandatory that the entire response be in Brazilian Portuguese.”*

In Brazilian Portuguese:

*“Responda de forma objetiva e direta. É obrigatório responder inteiramente em português do Brasil.”*

### 2.10 Generation Parameter Selection

Hyperparameter selection involved a temperature grid search followed by a repetition-penalty grid search. Temperature tuning used RAG-Combined and the first three questions in the evaluation sequence. Candidate temperatures were 0.0, 0.1, 0.3, 0.5, 0.7, and 0.9. For each temperature, the system generated one response for each tuning question and calculated cosine similarity between the question and response using LaBSE embeddings (Feng et al., 2022). Tuning averaged the three similarity values and selected the temperature with the highest mean (0.7).

Subsequently, repetition-penalty tuning used the same three questions and RAG-Combined. Candidate values were 1.0, 1.1, 1.15, 1.2, 1.3, and 1.4. For each value, the system generated one response per tuning question and calculated the same LaBSE cosine similarity. Tuning averaged the three similarity values and selected the value with the highest mean (1.10). Final generation settings comprised a temperature of 0.7, top_p=0.95, do_sample=True, a repetition penalty of 1.10, and a maximum of 512 newly generated tokens. Repeated experimental runs used five seeds: 29, 32, 41, 12, and 38.

Separate auxiliary models supported retrieval and faithfulness assessment. The retrieval cross-encoder, cross-encoder/mmarco-mMiniLMv2-L12-H384-v1, scored query–chunk pairs and determined the retrieval ranking, whereas the NLI model, MoritzLaurer/mDeBERTa-v3-base-mnli-xnli, classified each response sentence against the retrieved context and returned entailment, neutral, and contradiction probabilities (Laurer, 2021). Decoding also used a LogitsProcessor (a method for modifying token scores before selection). This processor identified vocabulary tokens containing non-Latin characters and assigned those tokens a logit of −∞. Decoding recorded token-level scores and used selected-token log probabilities to calculate summed log-likelihood, mean log-likelihood, and perplexity.

### 2.11 Automated Response Evaluation

Data preparation created a unit identifier from the term and question and retained the generation mode. Repeated seed-level observations were then averaged within each term–question–mode unit for the metrics used in Bayesian comparisons. Automated metrics included generation time, input-token count, output-token count, tokens per second, type-token ratio, and average sentence length. Type-token ratio divided unique word tokens by total word tokens in each generated response, and average sentence length represented the mean number of word tokens per sentence.

Semantic evaluation calculated semantic_similarity with paraphrase-multilingual-MiniLM-L12-v2. Without reference answers, each question served as the comparison target. Semantic alignment was measured using the cosine similarity between the embeddings of each question and its corresponding response.

### 2.12 Natural Language Inference and Faithfulness Evaluation

NLI did not perform retrieval reranking. Specifically, retrieval used cross-encoder/mmarco-mMiniLMv2-L12-H384-v1 to score query–chunk relevance, whereas the faithfulness stage used MoritzLaurer/mDeBERTa-v3-base-mnli-xnli to classify support relations between generated response sentences and the retrieved context.

For each RAG response with non-empty context, the pipeline split the response into sentences using punctuation-based segmentation. NLI evaluation paired each sentence with the concatenated retrieved context and passed each sentence–context pair to the NLI pipeline. In turn, NLI returned probabilities for entailment, neutral, and contradiction. For each response, NLI evaluation retained the mean probability for each label and the minimum sentence-level entailment probability.

The metric faithfulness_safe combined the mean entailment and neutral probabilities across the *S* response sentences:

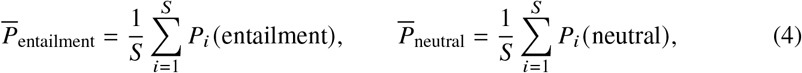

and

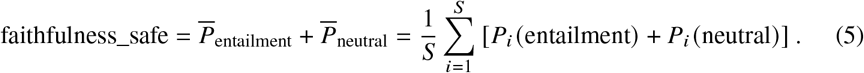

This measure represents non-contradiction with the retrieved context rather than entailment alone. NLI evaluation retained mean contradiction probability and minimum entailment probability as diagnostic measures. Automated evaluation did not compute faithfulness for No-RAG because no retrieved context was available.

### 2.13 Retrieval and Information-Retrieval Metrics

Retrieval logs recorded candidate counts before and after context selection, mean hybrid retrieval score, and the proportion of candidates used in context. Retrieval analysis also calculated Spearman rank correlation between dense FAISS scores and BM25 scores over the logged retrieval candidates. The correlation compared dense and lexical retrieval rankings based on FAISS and BM25 scores; it did not compare FAISS scores with cross-encoder scores.

Retrieval evaluation calculated Precision@5 (proportion of relevant items among the top five), pooled Recall@5 (proportion of judged relevant items retrieved within the top five), Mean Reciprocal Rank (MRR; mean inverse rank of the first relevant item), and normalized Discounted Cumulative Gain at five (nDCG@5; position-weighted relevance relative to the ideal ranking) only when ground-truth identifiers for relevant documents were available. Without ground-truth identifiers, the pipeline set these retrieval metrics to missing and excluded them from the Bayesian retrieval comparisons. When ground truth was available, the analysis defined relevance at the level of retrieved chunk or document identifiers. Precision@5 and pooled Recall@5 used the first five ranked items, with recall defined relative to the pool of judged relevant items for each question. MRR used the reciprocal rank of the first relevant item, and nDCG@5 used binary gains with logarithmic rank discounting (Järvelin & Kekäläinen, 2002).

### 2.14 Context Truncation Analysis

A post-hoc analysis quantified context truncation and tested its association with perplexity. Context analysis loaded the five seed-level CSV files, reconstructed context lengths with the Qwen/Qwen2.5-7B-Instruct tokenizer, and classified a context as truncated when its untruncated token count reached or exceeded the 2,048-token context limit used during generation. This analysis retained the context_tokens and was_truncated variables for statistical modelling.

Truncation frequency was first summarised by generation mode. No-RAG was then excluded from the inferential model because that condition provided no retrieved context. Statistical modelling excluded infinite perplexity values and fitted a linear mixed-effects model with perplexity as the dependent variable, generation mode and truncation status as fixed effects, and a random intercept for question. Model fitting used restricted maximum likelihood (REML), and a two-sided threshold of *p* < 0.05 defined statistical significance in this post-hoc sensitivity test. This model evaluated whether context truncation remained associated with perplexity after accounting for differences between generation modes and repeated observations from the same question. This analysis supplemented the primary Bayesian model without changing the primary generation configuration or the reported Bayesian comparisons.

### 2.15 Human Evaluation and Validation Procedure

Two certified audiologists independently evaluated anonymised responses after a calibration session. Generation-condition identities remained masked during assessment. Each response received a 0–2 ordinal score for health information validity and contextual grounding. Validity measured clinical correctness, completeness, and clarity for patients without specialist knowledge. Contextual grounding measured the degree of consistency between the response and question context. One audiologist assessed all generated responses (100%), and the second independently assessed a stratified random sample of 30% (random seed 42). Sampling applied the same stratified 30% sampling procedure to the retrieval-chunk evaluation pool. The second evaluator independently rated the relevance of the sampled retrieval chunks. Retrieval materials comprised the top five candidates per question and RAG condition. Contextual grounding assessed how coherent and appropriate the response was relative to the question across all conditions. Automated faithfulness evaluated the response’s relationship to retrieved evidence (restricted to RAG conditions).

Automated metrics were matched to the human evaluation records. Spearman rank correlations quantified associations between health information validity and question–answer semantic alignment, and between contextual grounding and faithfulness_safe. Faithfulness correlations included only RAG responses with non-empty retrieved context. Correlation analysis calculated overall and condition-specific estimates and adjusted *p*-values using the Benjamini–Hochberg procedure (Benjamini & Hochberg, 1995). Separately, the analysis used quadratic weighted Gwet’s AC_2_ to quantify inter-rater agreement among the human evaluators (Gwet, 2014).

### 2.16 Cross-Encoder Threshold Sensitivity Analysis

A descriptive sensitivity analysis examined cross-encoder filtering. Thresholds ranged from −2.0 to 5.0 in increments of 0.5. Validation sampling assigned 30% of unique questions to validation using random seed 42 and kept all records from the same question in the same subset. For each threshold, the analysis calculated the mean number of retained documents, the mean cross-encoder score among retained documents, and the proportion of queries with no retained documents. Queries with no retained documents contributed zero to the mean number of retained documents. Sensitivity analysis examined evidence retention and cross-encoder scores across thresholds.

### 2.17 Statistical Analysis

Primary outcomes were (i) question–answer semantic alignment (semantic_similarity), compared across the four generation conditions (No-RAG, RAG-WP, RAG-WD and RAG-Combined) and (ii) contextual faithfulness (faithfulness_safe), assessed across RAG conditions with non-empty retrieved context. As secondary outcomes, the analysis calculated retrieval metrics (Precision@5, Recall@5, MRR and nDCG@5) and included independent human assessment of health information validity and contextual grounding.

#### 2.17.1 Data Preparation and Aggregation

Data preparation concatenated all seed-level CSV files before statistical modelling, formed a unit identifier by combining the term and question and aggregated repeated seed-level observations by unit identifier, term, question, and generation mode. Aggregation averaged available metric values across the five seeds before Bayesian modelling. Primary semantic analysis compared the four generation conditions pairwise using the question–answer semantic-alignment metric. Additional analyses evaluated faithfulness_safe among RAG conditions and generation-efficiency measures, including generation time, input tokens, output tokens, and tokens per second. Retrieval metrics entered pairwise models only when ground-truth retrieval labels were available. For WP and WD, the analysis also compared the four retrieval metrics using two-sided paired-samples *t*-tests across the same questions. Descriptive statistics included means and standard deviations.

#### 2.17.2 Paired Bayesian Model

Observations paired by term and question preserved the within-question experimental structure. The 60 patient-informed questions were nested within six audiology terms, with 10 questions generated for each term. To account for this clustering structure, when more than one term contributed data, the model included a non-centred term-level random effect. For each contrast, the vector of paired differences was centred at its sample mean and divided by its sample standard deviation before model fitting. Standardised paired differences followed a Student-*t* likelihood with fixed degrees of freedom *ν* = 7. A Normal(0, 1) prior governed the standardised mean difference, and a Half-Normal(1) prior governed the residual scale. Term-level standard deviation followed a Half-Normal(0.7) prior, with term offsets obtained by centring standard-Normal draws and multiplying them by the term-level standard deviation. Posterior draws of the mean difference were transformed back to the original metric scale before inference. Contrasts were expressed as the first condition minus the second condition.

#### 2.17.3 Posterior Sampling and Model Analysis

PyMC’s No-U-Turn Sampler sampled posterior distributions (Hoffman & Gelman, 2014). Each model used four chains, 1,500 posterior draws per chain, 2,000 tuning iterations, a target acceptance probability of 0.99, one processing core, and random seed 42. Convergence assessment used *R̂* and bulk effective sample size (Vehtari et al., 2021). A comparison was considered computationally valid only when it produced no divergent transitions, a maximum *R̂* ≤ 1.05, and a minimum bulk effective sample size of at least 100. Comparisons that failed any criterion had their posterior summaries set to missing.

#### 2.17.4 Posterior Inference and Multiple Comparisons

Posterior summaries for valid contrasts included the median and 95% credible interval defined by the 2.5th and 97.5th posterior quantiles. Posterior probabilities quantified differences greater than and less than zero. ROPE (region of practical equivalence) defines an interval around zero within which effect sizes are considered practically negligible. This study set the ROPE width to zero. Accordingly, posterior probabilities quantified the direction of differences relative to a point null rather than practical equivalence. False-sign rate equalled one minus the larger directional probability (Stephens, 2017). FDR (false discovery rate) control ranked contrasts by false-sign rate within each metric family and calculated the cumulative mean false-sign rate. Contrasts with a cumulative mean at or below *q* = 0.05 were selected. Metric families comprised semantic alignment, faithfulness, retrieval performance, and generation efficiency.

#### 2.17.5 Statistical Power Analysis

A simulation-based power analysis assessed whether 60 paired observations of patient-informed questions could detect standardised effects on the primary semantic-alignment outcome. Power estimation used a closed-form normal–normal posterior approximation to reduce computation, unlike the primary Bayesian models, which were fitted using the No-U-Turn Sampler (NUTS, an adaptive Hamiltonian Monte Carlo algorithm) in PyMC.

In each scenario, simulation drew 1,000 datasets of 60 paired differences from a Student’s *t*-distribution (*t_ν_*) with *ν* = 7 degrees of freedom, matching the primary likelihood. Across scenarios, the location parameter took values *d* = 0.10, 0.20, 0.30, 0.50, or the observed effect size. Effect-size estimation used the 60 RAG-Combined-minus-No-RAG paired differences in question–answer semantic alignment, averaged across the five seeds per question: *d*_obs_ = 0.316 (0.32 when rounded to two decimal places). Raw-scale mean difference and sample standard deviation were 0.012 and 0.039, respectively, after rounding. The opposite sign of the primary posterior estimate (−0.012) reflects the No-RAG-minus-RAG-Combined contrast convention.

Posterior approximation combined a Normal(0, 1) prior with each simulated sample mean and standard error to approximate the posterior of the standardised paired difference. Detection required a 95% credible interval, defined as the posterior mean ±1.96 posterior standard deviations, to exclude zero. Power equalled the proportion of simulated datasets meeting this criterion. Simulation fixed random seeds for reproducibility (seed = 42, incremented per simulation).

### 2.18 Reproducibility and Computational Environment

Response generation exported one CSV file per experimental seed containing the term, question, generation mode, response, timing, token counts, log-likelihood summaries, retrieval metadata, retrieval scores, and generation context. Auxiliary scripts prepared masked human-evaluation files and generated the cross-encoder threshold-sensitivity analysis. Statistical analyses used the seed-level result files to produce the pairwise Bayesian results.

The researcher performed local transcription and corpus preparation offline on a Windows 64-bit system with an Intel i5-1235U CPU and 8 GB RAM. Python 3.12 and Jupyter Notebook (version 7) were used for transcription, corpus normalisation, and lexical analysis. Model experiments ran on Kaggle using a 30 GB Intel Xeon CPU and two NVIDIA Tesla T4 GPUs. The generation model was Qwen/Qwen2.5-7B-Instruct with 4-bit quantisation via bitsandbytes (0.50.0). Sequential inference processed one query–condition pair at a time. Research data and analysis code are available in the Zenodo repository (https://doi.org/10.5281/zenodo.24696052).

Generation and evaluation used Python 3.12 with PyTorch (2.14.0), Transformers (5.17.0), Sentence-Transformers (6.0.1), bitsandbytes (0.50.0), FAISS (1.15.0), NumPy (2.5.3), Vosk (0.3.45), and rank-bm25 (0.2.2). Statistical analysis used pandas (3.0.5), SciPy (1.18.1), ArviZ (1.3.1), PyMC (6.3.1), Matplotlib (3.11.1), and statsmodels (0.15.0). Embedding, cross-encoder, and NLI models ran separately from the generation model.

The researcher performed language-model inference in the cloud using researcher-formulated prompts and public knowledge bases. The evaluation run took 4 h 00 min and consumed 1.1668 kWh, with estimated emissions of 583.32 g CO_2_ according to CodeCarbon (3.2.9) for a US datacentre.

## 3 Results

### 3.1 Retrieval Performance

Retrieval analysis compared Wikipedia (WP) and Wikidata (WD) across 60 queries. Table 2 summarises the retrieval metrics and paired comparisons. WP achieved Precision@5 of 0.823 (±0.199), pooled Recall@5 of 0.505 (±0.081), MRR of 0.931 (±0.180), and nDCG@5 of 0.924 (±0.119), whereas WD achieved corresponding values of 0.810 (±0.216), 0.495 (±0.081), 0.950 (±0.169), and 0.913 (±0.117). Paired-samples *t*-tests showed no statistically significant differences between WP and WD for Precision@5 (*p* = .610), pooled Recall@5 (*p* = .622), MRR (*p* = .565), or nDCG@5 (*p* = .638). Likewise, posterior credible intervals for all four contrasts included zero. Neither knowledge source showed a clear retrieval advantage.

**Table 2.** Retrieval performance for WD and WP sources and paired comparisons with Bayesian 95% credible intervals (CrIs) and frequentist *t*-statistics and *p*-values from paired-samples *t*-tests. Source-level values are means (± SD).

| Source | Precision@5 | Pooled Recall@5 | MRR | nDCG@5 |
|---|---|---|---|---|
| WD | 0.810 (±0.216) | 0.495 (±0.081) | 0.950 (±0.169) | 0.913 (±0.117) |
| WP | 0.823 (±0.199) | 0.505 (±0.081) | 0.931 (±0.180) | 0.924 (±0.119) |
| Δ WP−WD | 0.013 | 0.010 | -0.019 | 0.011 |
| 95% CrI | [-0.039, 0.065] | [-0.031, 0.052] | [-0.087, 0.048] | [-0.035, 0.056] |
| *t* (df = 59) | 0.51 | 0.50 | -0.58 | 0.47 |
| *p* | .610 | .622 | .565 | .638 |

### 3.2 Semantic Alignment

Primary Bayesian analysis compared all six pairs of generation conditions across the semantic-alignment outcome (*N* = 60). Figure 2 displays the posterior differences and 95% credible intervals. Posterior evidence for semantic alignment favoured RAG-Combined over No-RAG (Posterior Difference = -0.012, 95% CrI [-0.027, 0.002], *P*(diff < 0) = 0.952, Bayesian FDR < .05) and RAG-WP alone (Posterior Difference = -0.006, 95% CrI [-0.014, 0.0005], *P*(diff < 0) = 0.967, Bayesian FDR < .05). Posterior evidence also favoured RAG-WD over No-RAG in semantic alignment (Posterior Difference = -0.007, 95% CrI [-0.016, 0.001], *P*(diff < 0) = 0.949, Bayesian FDR < .05). By contrast, pairwise comparisons showed no clear difference between RAG-WP and RAG-WD, between RAG-WD and RAG-Combined, or between RAG-WP and No-RAG. Posterior evidence favoured RAG-Combined and RAG-WD over No-RAG in question–answer semantic alignment. Evidence for an advantage of RAG-Combined over RAG-WD remained inconclusive.

**Fig. 2.**
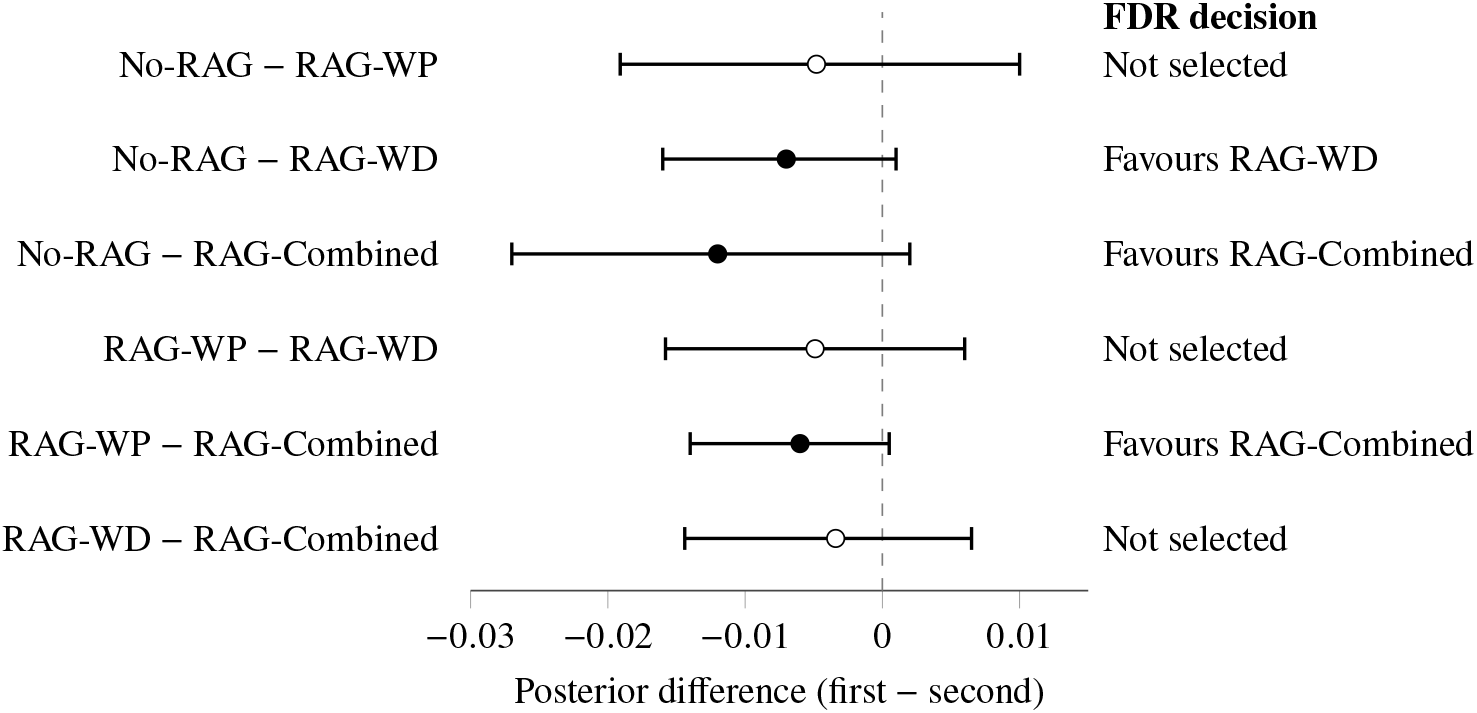
Pairwise posterior differences in question–answer semantic alignment with 95% credible intervals (CrIs). Negative differences favour the second condition; positive differences favour the first. Filled points indicate contrasts selected by the Bayesian false-discovery-rate (FDR) procedure at 5%; open points indicate contrasts not selected. Selection does not require the 95% CrI to exclude zero. RAG-WP, Wikipedia-based RAG; RAG-WD, Wikidata-based RAG; RAG-Combined, RAG with both sources.

### 3.3 Contextual Faithfulness

Bayesian analysis evaluated faithfulness_safe across the RAG conditions. No-RAG was excluded because it had no retrieved context against which to assess faithfulness. Pairwise comparisons included *N* = 48 paired observations for RAG-WP versus RAG-Combined and *N* = 19 for RAG-WD versus RAG-Combined. Figure 3 shows the FDR decisions for all three contrasts and the posterior differences with 95% credible intervals for the two selected contrasts. The RAG-WD–RAG-Combined contrast favoured RAG-Combined (Posterior Difference = -0.096, 95% CrI [-0.172, -0.021], *P*(diff < 0) = 0.995, Bayesian FDR < .05). Separately, comparison of RAG-WP with RAG-WD favoured RAG-WP: the posterior difference was 0.091 (95% CrI [0.018, 0.172]), with *P*(diff > 0) = 0.992 and Bayesian FDR < .05. By contrast, Bayesian FDR control did not select the contrast between RAG-WP and RAG-Combined. Posterior evidence favoured both RAG-WP and RAG-Combined over RAG-WD in faithfulness_safe.

**Fig. 3.**
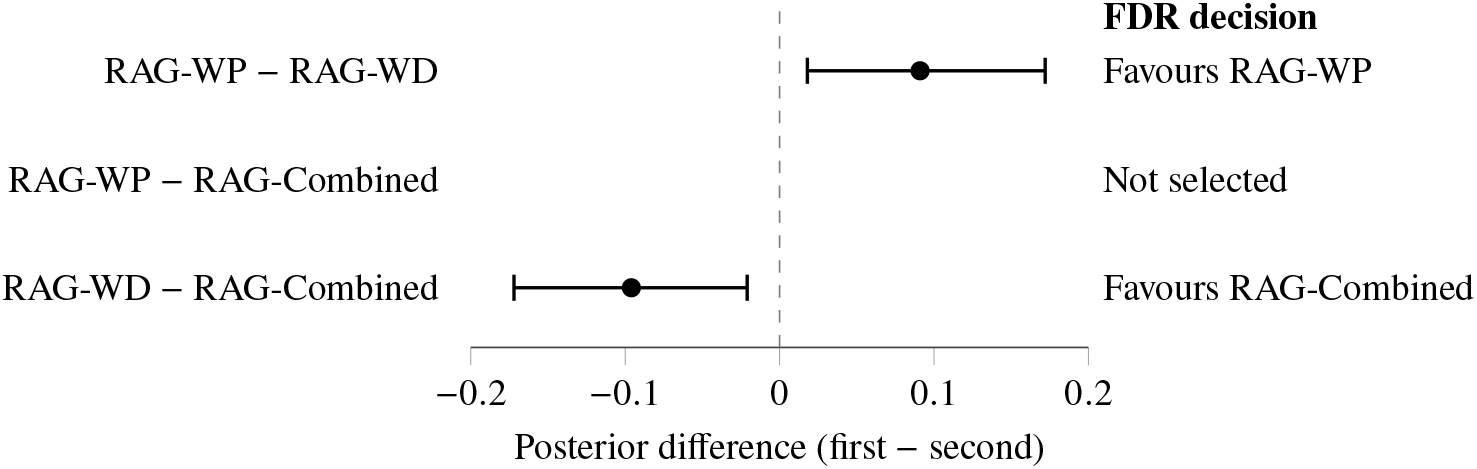
Pairwise posterior differences in faithfulness_safe with 95% credible intervals (CrIs). Negative differences favour the second condition; positive differences favour the first. Filled points indicate contrasts selected by the Bayesian FDR procedure at 5%. Posterior estimates and intervals are displayed for the two selected contrasts, and FDR decisions are displayed for all three contrasts. No-RAG has no retrieved context and is not included. RAG-WP, Wikipedia-based RAG; RAG-WD, Wikidata-based RAG; RAG-Combined, RAG with both sources.

### 3.4 Sensitivity Analyses

#### 3.4.1 Question-Level Random Intercepts and Context Truncation

Post-hoc truncation analysis examined 1,200 seed-level records to determine whether the 2,048-token context limit affected generation behaviour. RAG-Combined contained 70 truncated contexts out of 300 records (23.33%), and RAG-WP contained 65 of 300 records (21.67%), whereas RAG-WD and No-RAG contained no truncated contexts. Mixed-effects modelling included 900 RAG observations across 60 questions, with 15 observations per question. To account for the non-independence of repeated observations from the same question, the model included a question-level random intercept, allowing baseline perplexity to vary across questions. Relative to RAG-Combined, RAG-WD showed higher perplexity (*β* = 0.025, SE=0.009, *p* = 0.003), whereas RAG-WP did not differ significantly from RAG-Combined (*β* = 0.014, SE=0.008, *p* = 0.074). After adjustment for generation mode, context truncation was associated with higher perplexity (*β* = 0.036, SE=0.015, *p* = 0.015, 95% CI [0.007, 0.065]). Model fitting converged under REML and estimated a question-level random-intercept variance of 0.005 and a residual scale of 0.0091, indicating variability in baseline perplexity across questions beyond the residual variability captured by the model. The association between context truncation and higher perplexity may indicate an influence of the 2,048-token context limit on generation behaviour.

#### 3.4.2 Cross-Encoder Threshold Sensitivity

Across the validation subset, increasing the cross-encoder threshold reduced evidence retention and increased the mean score of retained documents (see Figure 4). Mean number of retained documents decreased from 3.07 at a threshold of −2.0 to 0.37 at 5.0, while the mean cross-encoder score increased from 1.390 to 7.473. The proportion of queries with no retained documents increased from 11.11% to 66.67% across the same range. At the threshold of 0, used in the main generation pipeline, the analysis retained an average of 1.85 documents per query and produced a mean cross-encoder score of 2.932; 33.33% of queries retained no documents.

**Fig. 4.**
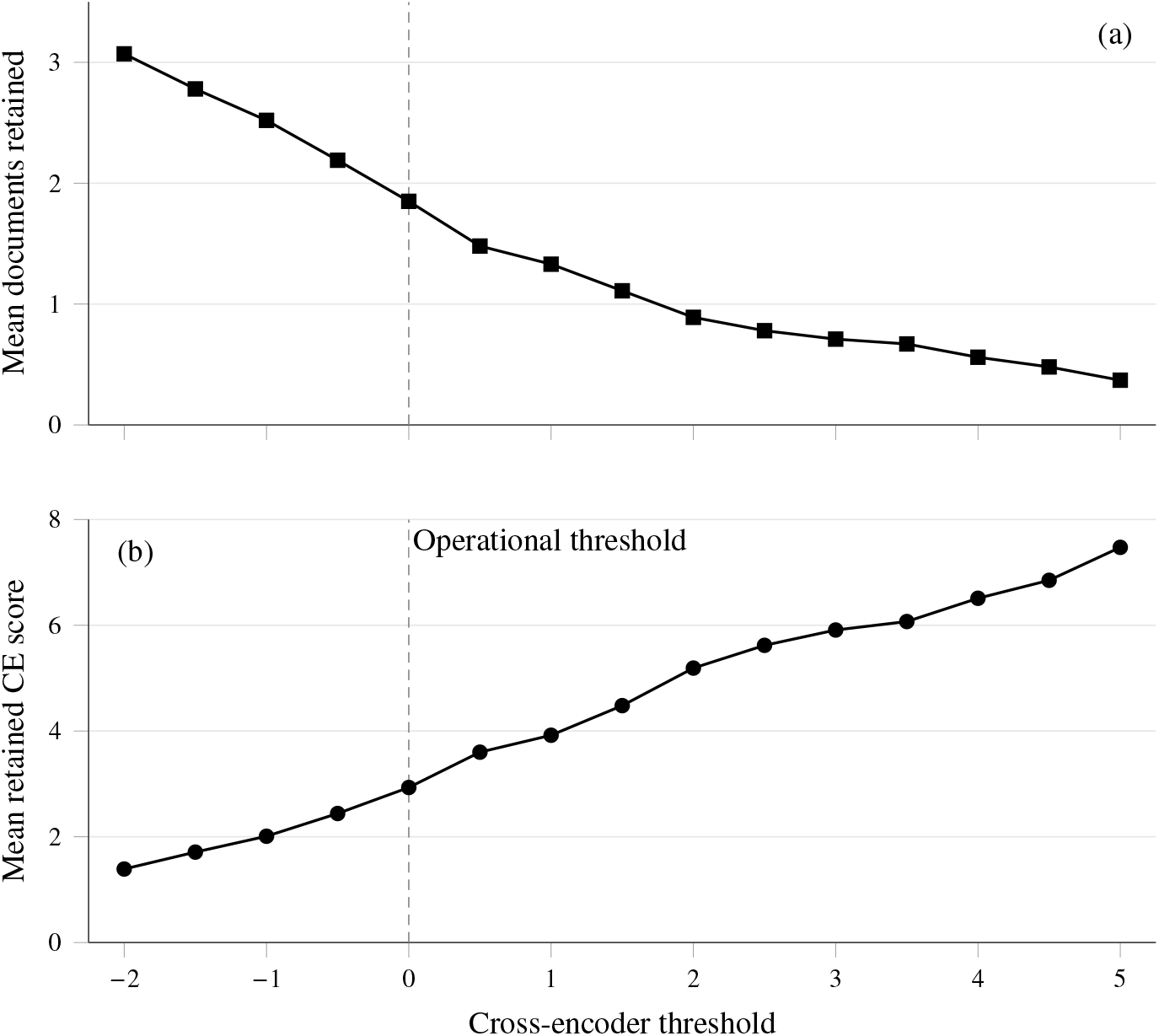
Cross-encoder (CE) threshold sensitivity in the validation subset. (a) Mean number of documents retained per query, including queries with no retained documents. (b) Mean CE score among retained documents. The vertical dashed line marks the operational threshold of zero.

### 3.5 Statistical Power Analysis

Power increased with effect size, from 10.4% for *d* = 0.10 to 26.6% for *d* = 0.20, 50.0% for *d* = 0.30, and 89.8% for *d* = 0.50. For the observed effect size (*d*_obs_ = 0.316), estimated power was 53.9%, indicating that detection probability was approximately 50% for an effect of this magnitude.

### 3.6 Human Agreement and Correlations

Table 3 summarises the descriptive statistics, inter-rater agreement, and associations between human and automated evaluation measures. This table describes human evaluation and associated automated metrics; primary Bayesian contrasts instead use question-level averages across seeds as described in Section 2.17.1. Health information validity and contextual grounding scores varied across generation conditions. Descriptively, mean values were higher in the RAG conditions than in No-RAG. Mean faithfulness_safe values were highest in RAG-WP and RAG-Combined. Nevertheless, overall associations between human and automated measures were weak and did not reach statistical significance after Benjamini–Hochberg correction.

**Table 3.**
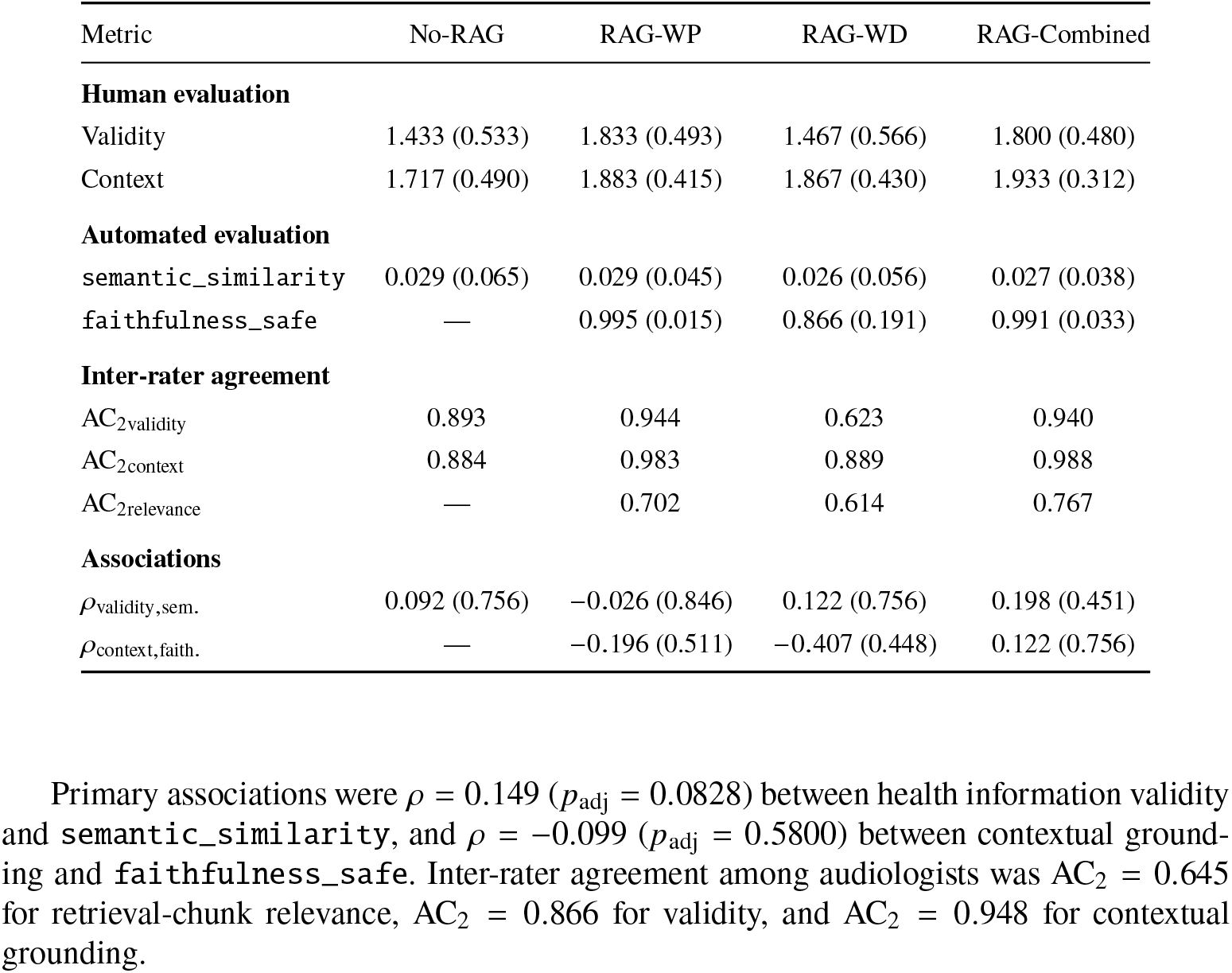
Descriptive statistics, inter-rater agreement, and associations between human and automated evaluation measures. Descriptive values are reported as mean (SD). Inter-rater agreement is reported as quadratic weighted Gwet’s AC_2_. Associations are reported as Spearman’s *ρ*, with Benjamini–Hochberg adjusted *p*-values in parentheses.

| Metric | No-RAG | RAG-WP | RAG-WD | RAG-Combined |
|---|---|---|---|---|
| **Human evaluation** |  |  |  |  |
| Validity | 1.433 (0.533) | 1.833 (0.493) | 1.467 (0.566) | 1.800 (0.480) |
| Context | 1.717 (0.490) | 1.883 (0.415) | 1.867 (0.430) | 1.933 (0.312) |
| **Automated evaluation** |  |  |  |  |
| semantic_similarity | 0.029 (0.065) | 0.029 (0.045) | 0.026 (0.056) | 0.027 (0.038) |
| faithfulness_safe | — | 0.995 (0.015) | 0.866 (0.191) | 0.991 (0.033) |
| **Inter-rater agreement** |  |  |  |  |
| AC<sub>2validity</sub> | 0.893 | 0.944 | 0.623 | 0.940 |
| AC<sub>2context</sub> | 0.884 | 0.983 | 0.889 | 0.988 |
| AC<sub>2relevance</sub> | — | 0.702 | 0.614 | 0.767 |
| **Associations** |  |  |  |  |
| *ρ*<sub>validity,sem.</sub> | 0.092 (0.756) | −0.026 (0.846) | 0.122 (0.756) | 0.198 (0.451) |
| *ρ*<sub>context,faith.</sub> | — | −0.196 (0.511) | −0.407 (0.448) | 0.122 (0.756) |

Primary associations were *ρ* = 0.149 (*p*_adj_ = 0.0828) between health information validity and semantic_similarity, and *ρ* = −0.099 (*p*_adj_ = 0.5800) between contextual grounding and faithfulness_safe. Inter-rater agreement among audiologists was AC_2_ = 0.645 for retrieval-chunk relevance, AC_2_ = 0.866 for validity, and AC_2_ = 0.948 for contextual grounding.

## 4 Discussion

This exploratory paired study compared semantic alignment and contextual faithfulness of SLM responses to patient-informed hearing-health questions in Brazilian Portuguese. Experimental comparisons covered four generation conditions: No-RAG, RAG-WP, RAG-WD, and RAG-Combined. The hypothesis anticipated improvements in question–answer semantic alignment and human-rated contextual grounding through retrieved evidence. It also anticipated differences between knowledge sources. Separately, retrieval analysis compared the ability of both sources to retrieve relevant evidence before generation. RAG may contribute differently to semantic alignment and contextual faithfulness across knowledge sources.

### 4.1 Retrieval Performance

Retrieval metrics showed no clear differences between the Wikipedia (WP) and Wikidata (WD) knowledge bases. Comparisons included Precision@5, pooled Recall@5, MRR, and nDCG@5. Neither source showed a clear retrieval advantage within the Portuguese-language hearing-health corpus. Despite structural differences, both sources provided context for the SLM. Verbalisation of Wikidata’s structured data and hybrid retrieval may have contributed to the similar retrieval scores. The retrieval pipeline combined dense embedding search, BM25 retrieval, cross-encoder reranking, and relevance-based filtering, consistent with retrieval-augmented approaches to medical question answering (Xiong et al., 2024).

RAG generation used a KV cache (key–value cache) to inject the retrieved context into the SLM. Retrieval metrics showed no clear differences between the two sources. Nevertheless, the absence of clear retrieval differences establishes neither retrieval equivalence nor equivalent contributions to generation. Nonetheless, contextual faithfulness varied across RAG conditions. Accordingly, retrieval performance alone may provide insufficient evidence of response quality (Salemi & Zamani, 2024). Medical question answering may benefit from direct assessment of response trustworthiness (del Barrio et al., 2026).

### 4.2 Semantic Alignment Across Generation Conditions

Bayesian analysis compared all six pairs of generation conditions for question–answer semantic alignment. Posterior evidence favoured RAG-Combined over No-RAG (posterior difference = -0.012; 95% CrI [-0.027, 0.002]; Bayesian FDR < 0.05). Separately, posterior evidence favoured RAG-Combined over RAG-WP (posterior difference = -0.006; 95% CrI [-0.014, 0.0005]; Bayesian FDR < 0.05). Posterior evidence also favoured RAG-WD over No-RAG (posterior difference = -0.007; 95% CrI [-0.016, 0.001]; Bayesian FDR < 0.05).

By contrast, comparisons between RAG-WP and RAG-WD, RAG-WD and RAG-Combined, and RAG-WP and No-RAG showed no clear differences. All three selected contrasts met the Bayesian FDR criterion. Nevertheless, their 95% credible intervals included zero. Posterior evidence supported higher semantic alignment for RAG-Combined and RAG-WD over No-RAG and for RAG-Combined over RAG-WP under the Bayesian decision criterion.

Posterior evidence favoured RAG-WD and RAG-Combined over No-RAG. Conversely, evidence for RAG-WP over No-RAG remained inconclusive. Differences in posterior evidence across the Wikipedia-based, Wikidata-based, and combined retrieval conditions may reflect a condition-dependent contribution of RAG to semantic alignment. Statistically, pairwise decisions depend on the estimated differences and their uncertainty. Absence of a clear difference between RAG-WP and RAG-WD provides insufficient evidence of equivalence. It also remains compatible with the posterior evidence favouring RAG-WD over No-RAG. Similarly, inconclusive evidence for RAG-WP over No-RAG provides insufficient evidence of adverse effects from Wikipedia-based retrieval.

Previous research has explored question answering across structured and unstructured information sources (Lehmann et al., 2024). Wikidata’s structure may have influenced semantic alignment. In RAG-Combined, free text and structured data may have complemented each other. Nevertheless, the experimental design did not isolate the effects of either characteristic. Retrieval comparisons provided insufficient evidence of an advantage for WP or WD. Accordingly, retrieval performance offered no clear explanation for the differences in semantic alignment.

RAG-WD and RAG-Combined may offer a semantic-alignment benefit over No-RAG. However, pairwise comparisons provided insufficient evidence of an additional benefit for RAG-Combined over RAG-WD. Retrieval from both sources and joint reranking may increase the computational cost of RAG-Combined.

### 4.3 Contextual Faithfulness Across RAG Conditions

Faithfulness analysis (faithfulness_safe) included only RAG conditions with non-empty retrieved context. The metric requires retrieved evidence and therefore excludes No-RAG. Comparisons assessed contextual faithfulness across RAG-WP, RAG-WD, and RAG-Combined. Accordingly, the analysis did not assess improvements in faithfulness relative to No-RAG.

Posterior evidence favoured RAG-Combined over RAG-WD in contextual faithfulness (posterior difference = -0.096; 95% CrI [-0.172, -0.021]; Bayesian FDR < 0.05). Separately, posterior evidence favoured RAG-WP over RAG-WD (posterior difference = 0.091; 95% CrI [0.018, 0.172]; Bayesian FDR < 0.05). By contrast, the Bayesian FDR procedure did not select the contrast between RAG-WP and RAG-Combined. RAG-WP and RAG-Combined may therefore provide higher contextual faithfulness than RAG-WD.

Pairwise comparisons included only questions with available faithfulness scores for both conditions. The comparison between RAG-WP and RAG-Combined included 48 pairs. By comparison, the RAG-WD–RAG-Combined contrast included 19 pairs. Differences in sample composition and estimation uncertainty may limit indirect comparisons. In addition, inconclusive evidence for the RAG-WP–RAG-Combined contrast provides insufficient evidence of equivalence between these conditions.

Operationally, faithfulness_safe represents the sum of mean entailment and neutral probabilities. A natural language inference model estimates these probabilities from response sentence–context pairs. The metric quantifies non-contradiction rather than factual or clinical support. Specifically, neutral classifications alone provide insufficient evidence of contextual support. Knowledge-source configuration may have contributed to differences in contextual faithfulness. However, retrieval metrics showed no clear advantage for either source. Retrieval metrics may correlate weakly with downstream RAG performance (Salemi & Zamani, 2024). The experimental design involved no independent manipulation of retrieval and generation. Hence, the contribution of each component to contextual faithfulness remains uncertain.

Posterior evidence favoured RAG-WP and RAG-Combined over RAG-WD in contextual faithfulness. However, comparisons provided insufficient evidence of an additional benefit from combining sources over RAG-WP alone. Jointly, the semantic alignment and contextual faithfulness results provide insufficient evidence of an advantage for any one configuration across outcomes. Claim-level evidence assessment and a common evaluation reference could support direct comparisons across all conditions, including No-RAG.

### 4.4 Comparison with Previous Studies

RAG performance in health question answering may depend on combinations of corpora, retrievers, and models (Xiong et al., 2024). More specifically, combining complementary structured and unstructured knowledge sources may benefit RAG performance. In turn, context selection and filtering may influence the benefit of combining sources (Yu et al., 2025). Posterior evidence favoured RAG-WD and RAG-Combined over No-RAG in semantic alignment. Nevertheless, pairwise comparisons provided insufficient evidence of an additional benefit for RAG-Combined over RAG-WD. WP and WD showed no clear differences in retrieval metrics despite differences in generated responses. Retrieval metrics may therefore explain only part of downstream RAG performance, consistent with previous research (Salemi & Zamani, 2024).

Automated semantic-alignment scores in the human-evaluation table had similar values across conditions (0.026–0.029). By contrast, mean human-rated validity scores were descriptively higher in all three RAG conditions than in No-RAG, particularly for RAG-WP (1.833) and RAG-Combined (1.800), compared with No-RAG (1.433). Contextual grounding also showed higher descriptive mean scores across the RAG conditions. Nevertheless, descriptive comparisons alone provide insufficient evidence of an inferential advantage for RAG. Correlation between semantic similarity and validity was weak (Spearman’s *ρ* = 0.149, adjusted *p* = 0.0828). Similarly, the association between automated faithfulness and human contextual grounding was not statistically significant after correction. Conceptually, question–answer semantic alignment and clinical validity measure different constructs. Human contextual grounding, in turn, concerns the question rather than fidelity to retrieved evidence. Accordingly, higher descriptive validity scores for RAG-WP do not contradict the absence of a clear automated alignment gain over No-RAG. Differences between human and automated scores may support the use of both evaluation methods in healthcare (Matos et al., 2026b; Gwóźdź-Broczkowska, 2026; Tam et al., 2024).

RAG evaluation frameworks distinguish aspects of response quality. For example, ARES assesses context relevance, answer relevance, and answer faithfulness (Saad-Falcon et al., 2024). By comparison, ASTRID (Automated and Scalable Triad for the Evaluation of RAG-based Clinical Question Answering Systems) assesses context relevance, refusal accuracy, and conversational faithfulness (He et al., 2025). Similarly, research on synthetic clinical documentation has combined lexical and semantic evaluation metrics (van Velzen et al., 2025). A systematic review also identified heterogeneity in healthcare RAG evaluation practices (Amugongo et al., 2025).

Previous reviews identified variability in language-model evaluation practices in healthcare and limited use of patient data (Bedi et al., 2025; Shool et al., 2025). More specifically, evidence on the clinical evaluation of SLMs remains limited (Gorenshtein et al., 2026). By comparison, this study combined automated metrics and human evaluation of SLM responses to patient-informed hearing-health questions in Brazilian Portuguese.

### 4.5 Limitations

This study used a convenience sample from a single site. A single audiologist formulated 60 questions based on lexical analysis of 15 patient interviews. Accordingly, sampling and question construction may limit generalisation to spontaneous patient questions. Human evaluation included independent assessment of 30% of responses by a second audiologist. Associations between automated and human metrics remained inconclusive. Moreover, the absence of clinically validated reference answers may limit the interpretation of semantic alignment as a measure of response quality. Evaluation of a single SLM and RAG architecture could also restrict generalisation to other models and retrieval configurations. Context truncation occurred in RAG-WP and RAG-Combined and was associated with higher perplexity. Separately, cross-encoder filtering resulted in no retained documents for 33.33% of validation queries at the operational threshold. Context availability may have influenced comparisons between generation conditions. Missing context also reduced the number of paired observations available for faithfulness comparisons. Finally, estimated statistical power for the observed effect was 53.9% (*d* = 0.316). Limited statistical power could partly explain the inconclusive comparisons.

### 4.6 Future Research

Future studies could evaluate clinically validated reference answers, more patient questions, and human evaluations with larger samples. More specifically, claim-level assessment of factual and clinical support could allow comparisons across all four generation conditions using a common reference. Separately, comparisons of SLMs and retrieval architectures could examine cross-encoder threshold calibration, context truncation, and the complementarity of knowledge sources. Computational cost and response quality could also inform comparisons between combined and single-source retrieval.

## 5 Conclusion

For SLM responses to patient-informed hearing-health questions in Brazilian Portuguese, posterior evidence favoured RAG-WD and RAG-Combined over No-RAG in semantic alignment. However, comparisons provided insufficient evidence of an additional semantic alignment benefit for RAG-Combined over RAG-WD. For contextual faithfulness, posterior evidence favoured RAG-WP and RAG-Combined over RAG-WD. Overall, no single configuration showed an advantage across all outcomes. Descriptively, human ratings favoured RAG. Nevertheless, associations between automated and human measures were weak and did not reach statistical significance after correction.

This exploratory study combined patient-informed question development with retrieval, semantic alignment, contextual faithfulness, and specialist assessment. Separate assessments of retrieval, semantic alignment, contextual faithfulness, and human ratings may aid interpretation of SLM responses. In particular, retrieval performance or semantic similarity alone may provide an incomplete assessment of response quality. Future studies could use clinically validated reference answers, expand human evaluation, and compare retrieval architectures and computational costs.

## Data Availability

Anonymised research data, Python scripts, and supplementary materials are available online in Zenodo (https://doi.org/10.5281/zenodo.24696052). Raw interview recordings and transcripts are not publicly available to protect participant privacy. Access is subject to reasonable request to the authors and applicable ethical restrictions.

## Supplementary information

The interview questionnaire and patient-informed questions are provided in Appendix A and Appendix B, respectively.

## Acknowledgements

The authors thank the interview participants for their time and contributions, the University of São Paulo (USP) for providing the research infrastructure, and Dr Odinaldo Rodrigues for his comments and suggestions on the manuscript.

## Declarations

### Ethics approval

The Research Ethics Committee of the Bauru School of Dentistry, University of São Paulo, approved the study under process no. 6.823.110, in accordance with Resolution 466/2012 of the Brazilian National Health Council. All participants provided written informed consent.

### Data availability

Anonymised data are available in Zenodo (10.5281/zenodo.24696052). Raw interview recordings and transcripts are not publicly available. Access is subject to reasonable request and applicable ethical restrictions.

### Code availability

Python scripts for data processing and statistical analysis are available in Zenodo (10.5281/zenodo.24696052).

### Author contributions

Conceptualisation: HGCM, LCBJ, and KFA. Data curation: HGCM and LCBJ. Funding acquisition: LCBJ. Investigation: HGCM, LCBJ, and LCP. Methodology: HGCM, LCBJ, KFA, KAPC, and LCP. Formal analysis: HGCM, LCBJ, and KFA. Interpretation of results: HGCM, LCBJ, KFA, KAPC, and LCP. Validation: KFA and KAPC. Supervision: LCBJ and KFA. Writing – original draft: HGCM and LCP. Writing – review and editing: all authors. This manuscript has been seen and approved by all listed authors.

### Use of AI-assisted tools

Proton Lumo assisted with language revision and refactoring of author-developed analysis code. All authors retain full responsibility for the analyses, code, and manuscript content and integrity.

## Appendix A Interview Questionnaire

1. O que você acha sobre precisar de ajuda em saúde ou de ouvir melhor? Você sente que precisa? (What do you think about needing help with your health or hearing better? Do you feel that you need it?)

2. Você sabe de algum problema de saúde que tenha agora? (Do you know of any health problem that you currently have?)

3. Você costuma buscar informações de saúde na internet? (Do you usually search for health information on the internet?)

4. Com que frequência você usa a internet? A sua internet é boa? (How often do you use the internet? Is your internet connection good?)

5. Como você costuma acessar a internet? Pelo celular, computador ou tablet? (How do you usually access the internet? Using a mobile phone, computer, or tablet?)

6. Você usa o Google para procurar informações sobre saúde? (Do you use Google to search for health information?)

7. Você costuma procurar informações de saúde nas redes sociais? (Do you usually search for health information on social media?)

8. Você assiste a vídeos sobre saúde no YouTube? (Do you watch health-related videos on YouTube?)

9. Você confia nas informações de saúde que encontra na internet? (Do you trust the health information you find on the internet?)

10. Já procurou informações de saúde na Wikipédia? (Have you ever searched for health information on Wikipedia?)

11. Se sim, você participa ativamente das informações de saúde na Wikipédia? (If so, do you actively contribute to health information on Wikipedia?)

12. Acha fácil encontrar informações confiáveis sobre saúde na internet? (Do you find it easy to find reliable health information on the internet?)

13. Como você se sente ao ler e entender informações de saúde online? (How do you feel when reading and understanding health information online?)

14. Você já usou ou ouviu falar de ferramentas de inteligência artificial? Já utilizou para buscar informações de saúde? (Have you ever used or heard of artificial intelligence tools? Have you ever used them to search for health information?)

## Appendix B Patient-relevant Questions

1. O que é colesteatoma? (What is cholesteatoma?)

2. Como o colesteatoma se forma? (How does cholesteatoma develop?)

3. Quais são os riscos do colesteatoma? (What are the risks of cholesteatoma?)

4. Por que o colesteatoma é perigoso? (Why is cholesteatoma dangerous?)

5. Quando o colesteatoma requer cirurgia? (When does cholesteatoma require surgery?)

6. O que causa o colesteatoma? (What causes cholesteatoma?)

7. Como o colesteatoma é diagnosticado? (How is cholesteatoma diagnosed?)

8. Quais são os sintomas do colesteatoma? (What are the symptoms of cholesteatoma?)

9. Por que o colesteatoma pode levar à perda auditiva? (Why can cholesteatoma lead to hearing loss?)

10. Quando o colesteatoma deve ser tratado com urgência? (When should cholesteatoma be treated urgently?)

11. O que é tontura? (What is dizziness?)

12. Como a tontura pode ser aliviada? (How can dizziness be relieved?)

13. Quais são as principais causas de tontura? (What are the main causes of dizziness?)

14. Por que sinto tontura com frequência? (Why do I frequently feel dizzy?)

15. Quando a tontura pode indicar algo grave? (When can dizziness indicate a serious condition?)

16. O que é tontura posicional benigna? (What is benign positional dizziness?)

17. Como diferenciar tontura de vertigem? (How can dizziness be distinguished from vertigo?)

18. Quais exames são usados para investigar tontura? (What tests are used to investigate dizziness?)

19. Por que a tontura piora ao levantar? (Why does dizziness worsen when standing up?)

20. Quando devo procurar um médico por causa da tontura? (When should I see a doctor about dizziness?)

21. O que é um aparelho auditivo? (What is a hearing aid?)

22. Como funciona um aparelho auditivo? (How does a hearing aid work?)

23. Quais são os tipos de aparelhos auditivos? (What are the types of hearing aids?)

24. Por que usar um aparelho auditivo? (Why use a hearing aid?)

25. Quando devo usar um aparelho auditivo? (When should I use a hearing aid?)

26. O que é um aparelho auditivo intra-auricular? (What is an in-the-ear hearing aid?)

27. Como escolher o melhor aparelho auditivo? (How can I choose the best hearing aid?)

28. Quais são os benefícios de usar aparelho auditivo? (What are the benefits of using a hearing aid?)

29. Por que os aparelhos auditivos melhoram a qualidade de vida? (Why do hearing aids improve quality of life?)

30. Quando devo trocar meu aparelho auditivo? (When should I replace my hearing aid?)

31. O que é perda auditiva? (What is hearing loss?)

32. Como a perda auditiva é diagnosticada? (How is hearing loss diagnosed?)

33. Quais são os sintomas da perda auditiva? (What are the symptoms of hearing loss?)

34. Por que ocorre a perda auditiva? (Why does hearing loss occur?)

35. Quando a perda auditiva precisa de tratamento? (When does hearing loss require treatment?)

36. O que é perda auditiva neurossensorial? (What is sensorineural hearing loss?)

37. Como prevenir a perda auditiva? (How can hearing loss be prevented?)

38. Quais são os graus de perda auditiva? (What are the degrees of hearing loss?)

39. Por que a perda auditiva pode afetar o equilíbrio? (Why can hearing loss affect balance?)

40. Quando a perda auditiva é considerada irreversível? (When is hearing loss considered irreversible?)

41. O que é otosclerose? (What is otosclerosis?)

42. Como a otosclerose afeta a audição? (How does otosclerosis affect hearing?)

43. Quais são os tratamentos para otosclerose? (What are the treatments for otosclerosis?)

44. Por que a otosclerose causa surdez? (Why does otosclerosis cause deafness?)

45. Quando a otosclerose deve ser operada? (When should otosclerosis be treated surgically?)

46. O que causa a otosclerose? (What causes otosclerosis?)

47. Como a otosclerose é diagnosticada? (How is otosclerosis diagnosed?)

48. Quais são os sintomas iniciais da otosclerose? (What are the early symptoms of otosclerosis?)

49. Por que a otosclerose afeta mais mulheres? (Why does otosclerosis affect more women?)

50. Quando a otosclerose pode levar à surdez total? (When can otosclerosis lead to total deafness?)

51. O que é zumbido no ouvido? (What is tinnitus?)

52. Como o zumbido no ouvido surge? (How does tinnitus develop?)

53. Quais são as causas do zumbido no ouvido? (What are the causes of tinnitus?)

54. Por que o zumbido no ouvido ocorre? (Why does tinnitus occur?)

55. Quando o zumbido no ouvido é preocupante? (When is tinnitus a cause for concern?)

56. O que é zumbido pulsátil? (What is pulsatile tinnitus?)

57. Como tratar o zumbido no ouvido? (How can tinnitus be treated?)

58. Quais são os fatores de risco para o zumbido? (What are the risk factors for tinnitus?)

59. Por que o zumbido piora à noite? (Why does tinnitus worsen at night?)

60. Quando o zumbido deve ser investigado com exames de imagem? (When should tinnitus be investigated using imaging tests?)

## References

Amugongo, L. M., Mascheroni, P., Brooks, S., Doering, S., & Seidel, J. (2025). Retrieval augmented generation for large language models in healthcare: A systematic review. PLOS Digital Health, 4(6), e0000877. 10.1371/journal.pdig.0000877.

Baayen, R. H., Beaman, K. V., & Ramscar, M. (2021). Deconfounding the effects of competition and attrition on dialect across the lifespan: A panel study of Swabian. In K. V. Beaman & I. Buchstaller (Eds.), Language variation and language change across the lifespan: Theoretical and empirical perspectives from panel studies (pp. 235–264). Routledge. 10.4324/9780429030314-10.

Bedi, S., Liu, Y., Orr-Ewing, L., Dash, D., Koyejo, S., Callahan, A., Fries, J. A., Wornow, M., Swaminathan, A., Lehmann, L. S., Hong, H. J., Kashyap, M., Chaurasia, A. R., Shah, N. R., Singh, K., Tazbaz, T., Milstein, A., Pfeffer, M. A., & Shah, N. H. (2025). Testing and evaluation of health care applications of large language models: a systematic review. JAMA, 333(4), 319–328. 10.1001/jama.2024.21700.

Benjamini, Y., & Hochberg, Y. (1995). Controlling the false discovery rate: a practical and powerful approach to multiple testing. Journal of the Royal Statistical Society: Series B (Methodological), 57(1), 289–300. 10.1111/j.2517-6161.1995.tb02031.x.

Capraro, V., Lentsch, A., Acemoglu, D., Akgun, S., Akhmedova, A., Bilancini, E., Bon-nefon, J.-F., Brañas-Garza, P., Butera, L., Douglas, K. M., Everett, J. A. C., Gigerenzer, G., Greenhow, C., Hashimoto, D. A., Holt-Lunstad, J., Jetten, J., Johnson, S., Kunz, W. H., Longoni, C., … Viale, R. (2024). The impact of generative artificial intelligence on socioeconomic inequalities and policy making. PNAS Nexus, 3(6), pgae191. 10.1093/pnasnexus/pgae191.

Chandanabhumma, P. P., Ratakonda, S., Panko, T., Cuculick, J., Hauser, P., Paasche-Orlow, M. K., Fetters, M. D., & McKee, M. M. (2024). Examining the differences of perceptions and experience with online health information accessibility between deaf and hearing individuals: a qualitative study. Patient Education and Counseling, 122, 108169. 10.1016/j.pec.2024.108169.

del Barrio, M., Laos, K., Vilchez Lara, M. J., Goicoechea García, C., & Menendez, H. D. (2026). Size doesn’t matter: assessing the trustworthiness of large language models in medical contexts: a focus on epidural information retrieval. Artificial Intelligence in Medicine, 175, 103379. 10.1016/j.artmed.2026.103379.

Dettmers, T., Pagnoni, A., Holtzman, A., & Zettlemoyer, L. (2023). QLoRA: Efficient finetuning of quantized LLMs. Advances in Neural Information Processing Systems, 36, 10088–10115. 10.52202/075280-0441.

Douze, M., Guzhva, A., Deng, C., Johnson, J., Szilvasy, G., Mazaré, P.-E., Lomeli, M., Hosseini, L., & Jégou, H. (2026). The Faiss library. IEEE Transactions on Big Data, 12(2), 346–361. 10.1109/TBDATA.2025.3618474.

Dwivedi, Y. K., Kshetri, N., Hughes, L., Slade, E. L., Jeyaraj, A., Kar, A. K., Baabdullah, A. M., Koohang, A., Raghavan, V., Ahuja, M., Albanna, H., Albashrawi, M. A., Al-Busaidi, A. S., Balakrishnan, J., Barlette, Y., Basu, S., Bose, I., Brooks, L., Buhalis, D.,… Wright, R. (2023). “So what if ChatGPT wrote it?” Multidisciplinary perspectives on opportunities, challenges and implications of generative conversational AI for research, practice and policy. International Journal of Information Management, 71, 102642. 10.1016/j.ijinfomgt.2023.102642.

Esmaeilzadeh, P. (2025). Ethical implications of using general-purpose LLMs in clinical settings: a comparative analysis of prompt engineering strategies and their impact on patient safety. BMC Medical Informatics and Decision Making, 25, 342. 10.1186/s12911-025-03182-6.

Eysenbach, G. (2023). The role of ChatGPT, generative language models, and artificial intelligence in medical education: a conversation with ChatGPT and a call for papers. JMIR Medical Education, 9, e46885. 10.2196/46885.

Feng, F., Yang, Y., Cer, D., Arivazhagan, N., & Wang, W. (2022). Language-agnostic BERT sentence embedding. In Proceedings of the 60th Annual Meeting of the Association for Computational Linguistics (Volume 1: Long Papers), 878–891. 10.18653/v1/2022.acl-long.62.

Gallifant, J., Afshar, M., Ameen, S., Aphinyanaphongs, Y., Chen, S., Cacciamani, G., Demner-Fushman, D., Dligach, D., Daneshjou, R., Fernandes, C., Hansen, L. H., Land-man, A., Lehmann, L., McCoy, L. G., Miller, T., Moreno, A., Munch, N., Restrepo, D., Savova, G., … Bitterman, D. S. (2025). The TRIPOD-LLM reporting guideline for studies using large language models. Nature Medicine, 31(1), 60–69. 10.1038/s41591-024-03425-5.

Garg, M., Raza, S., Rayana, S., Liu, X., & Sohn, S. (2026). The rise of small language models in healthcare: A comprehensive survey. Computer Science Review, 62, 100999. 10.1016/j.cosrev.2026.100999.

Gorenshtein, A., Omar, M., Barash, Y., Kruskal, J. B., Ahmed, M., Brook, O. R., Illigens, B., Nadkarni, G. N., & Klang, E. (2026). Small language models in clinical medicine: a systematic review of performance, safety, and deployment feasibility. *Journal of the American Medical Informatics Association*, ocag164. 10.1093/jamia/ocag164.

Goyal, N., Gao, C., Chaudhary, V., Chen, P.-J., Wenzek, G., Ju, D., Krishnan, S., Ranzato, M., Guzmán, F., & Fan, A. (2022). The FLORES-101 evaluation benchmark for low-resource and multilingual machine translation. Transactions of the Association for Computational Linguistics, 10, 522–538. 10.1162/tacl_a_00474.

Gwet, K. L. (2014). Handbook of Inter-Rater Reliability: The Definitive Guide to Measuring the Extent of Agreement Among Raters (4th ed.). Advanced Analytics, LLC.

Gwóźdź-Broczkowska, A. (2026). AI-generated patient instructions as safety-critical communication: a provisional evidence-informed framework for clinical deployment. International Journal of Medical Informatics, 221, 106645. 10.1016/j.ijmedinf.2026.106645.

Harrer, S. (2023). Attention is not all you need: the complicated case of ethically using large language models in healthcare and medicine. eBioMedicine, 90, 104512. 10.1016/j.ebiom.2023.104512.

Hasan, M. J., Rahman, F., & Mohammed, N. (2025). OptimCLM: optimizing clinical language models for predicting patient outcomes via knowledge distillation, pruning and quantization. International Journal of Medical Informatics, 195, 105764. 10.1016/j.ijmedinf.2024.105764.

Hazelwood, S., Dermer, J., Wood, N., Waldmann, J., & Neville, S. (2026). Accessibility, barriers, and care: an integrative literature review of deaf and hard-of-hearing patients in emergency departments. Journal of Emergency Nursing, 52(2), 486–499. 10.1016/j.jen.2025.10.018.

He, Y. V., Chowdhury, M., Joselowitz, J., Higham, A., & Lim, E. (2025). ASTRID – An automated and scalable TRIaD for the evaluation of RAG-based clinical question answering systems. Findings of the Association for Computational Linguistics: ACL 2025, 16700–16716. 10.18653/v1/2025.findings-acl.857.

Hoffman, M. D., & Gelman, A. (2014). The No-U-Turn Sampler: adaptively setting path lengths in Hamiltonian Monte Carlo. Journal of Machine Learning Research, 15(47), 1593–1623. https://jmlr.org/papers/v15/hoffman14a.html.

Järvelin, K., & Kekäläinen, J. (2002). Cumulated gain-based evaluation of IR techniques. ACM Transactions on Information Systems, 20(4), 422–446. 10.1145/582415.582418.

Laurer, M. (2021). mDeBERTa-v3-base-mnli-xnli (model card). Hugging Face. https://huggingface.co/MoritzLaurer/mDeBERTa-v3-base-mnli-xnli.

Lehmann, J., Bhandiwad, D., Gattogi, P., & Vahdati, S. (2024). Beyond Boundaries: A Human-like Approach for Question Answering over Structured and Unstructured Information Sources. Transactions of the Association for Computational Linguistics, 12, 786–802. 10.1162/tacl_a_00671.

Matos, H. G. C., Vieira, S. K., Alvarenga, K. F., Berberian, A. P., & Jacob, L. C. B. (2026a). Modelagem de tópicos em letramento digital com modelos de linguagem: análise qualicomputacional de entrevistas em saúde auditiva. SciELO Preprints. 10.1590/SciELOPreprints.17666.

Matos, H. G. C., Wasmann, J.-W. A., Morata, T. C., Alvarenga, K. de F., & Jacob, L. C. B. (2026b). Large language models readability classification: A variability analysis of sources and metrics. medRxiv, 2026.02.20.26346638. 10.64898/2026.02.20.26346638.

Mehdi, M., Okoli, C., Mesgari, M., Nielsen, F. Å., & Lanamäki, A. (2017). Excavating the mother lode of human-generated text: A systematic review of research that uses the Wikipedia corpus. Information Processing & Management, 53(2), 505–529. 10.1016/j.ipm.2016.07.003.

Miao, B. Y., Chen, I. Y., Williams, C. Y. K., Davidson, J., Garcia-Agundez, A., Sun, S., Zack, T., Saria, S., Arnaout, R., Quer, G., Sadaei, H. J., Torkamani, A., Beaulieu-Jones, B., Yu, B., Gianfrancesco, M., Butte, A. J., Norgeot, B., & Sushil, M. (2025). The MI-CLAIM-GEN checklist for generative artificial intelligence in health. Nature Medicine, 31(5), 1394–1398. 10.1038/s41591-024-03470-0.

Morata, T. C., Zucki, F., Arrigo, A. J., Cruz, P. C., Gong, W., Matos, H. G. C. de, Montilha, A. A. P., Peschanski, J. A., Cardoso, M. J., Lacerda, A. B. M., Berberian, A. P., Araujo, E. S., Luders, D., Duarte, J. L., Jacob, R. T. de S., Chadha, S., Mietchen, D., Rasberry, L., Alvarenga, K. de F., & Jacob, L. C. B. (2024). Strategies for crowdsourcing hearing health information: a comparative study of educational programs and volunteer-based campaigns on Wikimedia. BMC Public Health, 24, 2646. 10.1186/s12889-024-20105-8.

Moulaei, K., Yadegari, A., Baharestani, M., Farzanbakhsh, S., Sabet, B., & Afrash, M. R. (2024). Generative artificial intelligence in healthcare: a scoping review on benefits, challenges and applications. International Journal of Medical Informatics, 188, 105474. 10.1016/j.ijmedinf.2024.105474.

Norman, C. D., & Skinner, H. A. (2006). eHealth literacy: essential skills for consumer health in a networked world. Journal of Medical Internet Research, 8(2), e9. 10.2196/jmir.8.2.e9.

Parmar, B., Henshaw, H., Howe, S., Dickinson, A. M., Rolfe, C., Le Mere, P., Blondiaux-Ding, E., Musker, Z., Stevenson, R., Hughes, S. E., Calvert, S., Stapleton, E., & Turton, L. (2025). “I always feel like I’m the first deaf person they have ever met”: Deaf awareness, accessibility and communication in the United Kingdom’s National Health Service (NHS): how can we do better? PLoS ONE, 20(5), e0322850. 10.1371/journal.pone.0322850.

Pfeiffer, J., Vulić, I., Gurevych, I., & Ruder, S. (2020). MAD-X: an adapter-based framework for multi-task cross-lingual transfer. In Proceedings of the 2020 Conference on Empirical Methods in Natural Language Processing (EMNLP), 7654–7673. 10.18653/v1/2020.emnlp-main.617.

Reddy, S. (2024). Generative AI in healthcare: an implementation science informed translational path on application, integration and governance. Implementation Science, 19(1), 27. 10.1186/s13012-024-01357-9.

Reimers, N., & Gurevych, I. (2020). Making monolingual sentence embeddings multilingual using knowledge distillation. In Proceedings of the 2020 Conference on Empirical Methods in Natural Language Processing (EMNLP), 4512–4525. 10.18653/v1/2020.emnlp-main.365.

Robertson, S., & Zaragoza, H. (2009). The probabilistic relevance framework: BM25 and beyond. Foundations and Trends in Information Retrieval, 3(4), 333–389. 10.1561/1500000019.

Saad-Falcon, J., Khattab, O., Potts, C., & Zaharia, M. (2024). ARES: An automated evaluation framework for retrieval-augmented generation systems. In Proceedings of the 2024 Conference of the North American Chapter of the Association for Computational Linguistics: Human Language Technologies (Volume 1: Long Papers), 338–354. 10.18653/v1/2024.naacl-long.20.

Salemi, A., & Zamani, H. (2024). Evaluating Retrieval Quality in Retrieval-Augmented Generation. In Proceedings of the 47th International ACM SIGIR Conference on Research and Development in Information Retrieval, 2395–2400. 10.1145/3626772.3657957.

Sallam, M. (2023). ChatGPT utility in healthcare education, research, and practice: systematic review on the promising perspectives and valid concerns. Healthcare, 11(6), 887. 10.3390/healthcare11060887.

Sentence Transformers. (2021). paraphrase-multilingual-MiniLM-L12-v2 (model card). Hugging Face. https://huggingface.co/sentence-transformers/paraphrase-multilingual-MiniLM-L12-v2.

Sentence Transformers. (2022). mmarco-mMiniLMv2-L12-H384-v1 (model card). Hugging Face. https://huggingface.co/cross-encoder/mmarco-mMiniLMv2-L12-H384-v1.

Shool, S., Adimi, S., Saboori Amleshi, R., Bitaraf, E., Golpira, R., & Tara, M. (2025). A systematic review of large language model (LLM) evaluations in clinical medicine. BMC Medical Informatics and Decision Making, 25(1), 117. 10.1186/s12911-025-02954-4.

Singhal, K., Azizi, S., Tu, T., Mahdavi, S. S., Wei, J., Chung, H. W., Scales, N., Tanwani, A., Cole-Lewis, H., Pfohl, S., Payne, P., Seneviratne, M., Gamble, P., Kelly, C., Babiker, A., Schärli, N., Chowdhery, A., Mansfield, P., Demner-Fushman, D., … Natarajan, V. (2023). Large language models encode clinical knowledge. Nature, 620(7972), 172–180. 10.1038/s41586-023-06291-2.

Stephens, M. (2017). False discovery rates: a new deal. Biostatistics, 18(2), 275–294. 10.1093/biostatistics/kxw041.

Tam, T. Y. C., Sivarajkumar, S., Kapoor, S., Stolyar, A. V., Polanska, K., McCarthy, K. R., Osterhoudt, H., Wu, X., Visweswaran, S., Fu, S., Mathur, P., Cacciamani, G. E., Sun, C., Peng, Y., & Wang, Y. (2024). A framework for human evaluation of large language models in healthcare derived from literature review. npj Digital Medicine, 7(1), 258. 10.1038/s41746-024-01258-7.

Terry, J., Davies, J., Wilks, R., Thomas, T., Vowles, S., Hunt, J., Rowberry, D., Nosek, M., & Humphreys, I. (2025). Enhancing empathy and understanding: developing a virtual reality simulation to educate healthcare students on deaf patient experiences. Clinical Simulation in Nursing, 108, 101825. 10.1016/j.ecns.2025.101825.

van Velzen, M., van der Willigen, R. F., de Beer, V. J., de Graaf-Waar, H. I., Janssen, E. R. C., van Leeuwen, S., van der Willigen, M. F., van der Willigen, M. J., Renardus, G., El Maaroufi, R., Satimin, S. J., Hartog, L. M., Hulsen, T., van Meeteren, N. L. U., & Scheper, M. C. (2025). Privacy-, linguistic-, and information-preserving synthesis of clinical documentation through generative agents. Frontiers in Artificial Intelligence, 8, 1644084. 10.3389/frai.2025.1644084.

Vehtari, A., Gelman, A., Simpson, D., Carpenter, B., & Bürkner, P.-C. (2021). Rank-normalization, folding, and localization: an improved R-hat for assessing convergence of MCMC (with discussion). Bayesian Analysis, 16(2), 667–718. 10.1214/20-BA1221.

Vrandečić, D., & Krötzsch, M. (2014). Wikidata: a free collaborative knowledgebase. Communications of the ACM, 57(10), 78–85. 10.1145/2629489.

World Health Organization. (2021). World report on hearing. https://iris.who.int/handle/10665/339913.

Xiong, G., Jin, Q., Lu, Z., & Zhang, A. (2024). Benchmarking retrieval-augmented generation for medicine. In Findings of the Association for Computational Linguistics: ACL 2024, 6233–6251. 10.18653/v1/2024.findings-acl.372.

Yang, A., Yang, B., Zhang, B., Hui, B., Zheng, B., Yu, B., Li, C., Liu, D., Huang, F., Wei, H., Lin, H., Yang, J., Tu, J., Zhang, J., Yang, J., Yang, J., Zhou, J., Lin, J., Dang, K., … Qiu, Z. (2025). Qwen2.5 technical report. *arXiv preprint*, arXiv:2412.15115v2. https://arxiv.org/abs/2412.15115v2.

Yu, S., Cheng, M., Liu, Q., Wang, D., Yang, J., Ouyang, J., Luo, Y., Lei, C., & Chen, E. (2025). Multi-Source Knowledge Pruning for Retrieval-Augmented Generation: A Benchmark and Empirical Study. In Proceedings of the 34th ACM International Conference on Information and Knowledge Management (CIKM 2025), 3931–3941. 10.1145/3746252.3761340.

